# Evaluating behavioural activation as an adjunct to intravenous ketamine for treatment-resistant depression: A parallel-arm, randomized proof-of-concept clinical trial protocol

**DOI:** 10.64898/2026.11.27.26369121

**Authors:** Jennifer L. Phillips, Suzannah Wojcik, Dominika Fus, Kelly Mascioli, Ifeoluwa F. Olaoluwa, Stefan Trivunovic, Jessica Clausen, Glenda O’Hara, Edward Horn, Jeanne Talbot

## Abstract

**Background:** Intravenous (IV) ketamine produces rapid antidepressant effects in individuals with treatment-resistant depression (TRD), but these benefits are often short-lived. Psychotherapy delivered during ketamine treatment may leverage ketamine’s proposed effects on neuroplasticity to facilitate behavioural change. Behavioural activation (BA), a structured and scalable psychotherapy for depression, may be particularly well suited to this approach. This study will evaluate the preliminary effects of concurrent BA and IV ketamine compared with IV ketamine alone in adults with TRD.

**Methods:** This single-site, prospective, parallel-arm, randomized proof-of-concept trial will recruit 60 adults aged 18-65 years with TRD. Participants will be randomized in a 1:1 ratio to receive either IV ketamine alone or concurrent IV ketamine and BA. During the 3-week induction phase, participants in both groups will receive racemic ketamine (0.5 mg/kg infused over 40 minutes) twice weekly. Participants in the intervention group will additionally receive BA twice weekly. At the end of the induction phase, participants demonstrating an antidepressant response, defined as at least a 50% reduction in Montgomery Åsberg Depression Rating Scale (MADRS) scores, will continue treatment for an additional 12 weeks, during which ketamine and BA will be administered weekly and then every other week.

**Aims:** The primary aim is to estimate between-group differences in change in MADRS scores from baseline to week 3. Secondary and exploratory aims will examine week 3 response and remission rates, change in depressive symptoms through week 15, as well as patient-reported quality of life, anhedonia, physical activity, and functional disability. Outcomes will be assessed by blinded clinical raters and analyzed using linear mixed-effects models.

**Discussion:** The results of this trial will provide preliminary evidence of whether BA provides additional benefits beyond IV ketamine for TRD to inform the design of future trials examining concurrent psychotherapy and ketamine.

**Trial registration:** ClinicalTrials.gov NCT07801703. Registered 02 SEP 2026.

## Introduction

Major depressive episodes are a leading cause of disability worldwide, affecting over 332 million people globally [1]. While the treatment of depression is multimodal, with medications frequently a cornerstone, current pharmacotherapies are limited by delayed onset of clinically meaningful antidepressant effects and significant relapse rates. In fact, approximately one-third of individuals with MDD who receive adequate treatment will experience treatment-resistant depression (TRD) [2], defined as a suboptimal response to two or more appropriate trials of medications for depression [3]. Individuals with TRD have a higher burden of illness, poorer quality of life, worse occupational and social outcomes, and greater risk of mortality [4]. Treatment resistance is associated with an increased risk of engaging in suicidal behaviours and an estimated 30% of individuals with TRD will have a suicide attempt in their lifetime [5]. To address these gaps in treatment, there has been growing interest in treatments with rapid-acting antidepressant effects and novel mechanisms of action, including racemic ketamine and its recently approved enantiomer, esketamine.

The discovery of the rapid antidepressant effects of subanaesthetic-dose ketamine has been hailed as a paradigm shift and one of the most important discoveries in the field of depression in the past 50 years [6]. The mechanism of action of ketamine as a glutamatergic N-methyl-D-aspartate (NMDA) receptor antagonist is thought to underlie its antidepressant effects. While single intravenous (IV) ketamine infusions elicit a rapid decrease in depressive symptoms in MDD [7], antidepressant effects are transient, lasting approximately 1 week following a single infusion [8]. Our group and others have demonstrated that repeated infusions yield cumulative and sustained reductions in depression and suicidal ideation with higher response rates than traditional pharmacotherapies for depression [9–11]. Despite these strengths, an enduring challenge in the field remains the longer-term maintenance of clinical benefits following an acute ketamine treatment course. Although sustained antidepressant effects and relapse prevention have been demonstrated with ongoing esketamine treatment [12,13], the field lacks an evidence-based strategy for preserving these gains once ketamine or esketamine is discontinued.

This unmet need has prompted investigation of several strategies to prolong the antidepressant effects of ketamine. These include administration of repeated ketamine infusions, which can extend clinical benefits,^9^ and transition from IV ketamine to intranasal esketamine in combination with an oral antidepressant [14,15]. Other studies have explored the use of oral pharmacological agents following ketamine discontinuation, including lithium [16] and riluzole [17], yet to date, no pharmacological strategy beyond ongoing ketamine or esketamine administration has demonstrated consistent efficacy in prolonging ketamine response in TRD [18]. Finally, non-pharmacological strategies, including cognitive behavioural therapy (CBT), have also been investigated as potential approaches to extend antidepressant effects following ketamine treatment [19,20].

Initial approaches to prolong the antidepressant effects of ketamine with psychotherapy focused on sequential treatment models. In a small study, 28 participants who responded positively to IV ketamine were subsequently randomized to either 16 weeks of CBT or treatment as usual. At 14 weeks following the final ketamine infusion, a more sustained improvement was reported in the group that received CBT [21]. Notwithstanding this preliminary promise, expanding treatment delivery requires the consideration of highly scalable behavioural interventions. One such intervention is behavioural activation (BA), a component of CBT for depression, which has been proposed as an adjunctive psychotherapy following ketamine treatment. BA is an empirically supported, structured, short-term psychotherapy that aims to reduce depressive symptoms by helping individuals re-engage with activities and relationships from which they have withdrawn because of depression [22]. Importantly, BA has been shown to be non-inferior to CBT for depression while being delivered by less extensively trained therapists at lower cost, supporting its potential for broader implementation and scalability [23]. Building on this rationale, our group conducted a case series evaluating sequential treatment with IV ketamine and BA [24]. In a pilot study of 10 participants with TRD who had responded to repeated IV ketamine infusions in a previous randomized controlled trial [10], participants not only maintained their gains following ketamine treatment but also demonstrated further improvements in depressive symptoms and functioning during BA [24]. Together, these preliminary findings support further investigation of adjunctive psychotherapy as a strategy to enhance and potentially prolong antidepressant outcomes following ketamine treatment.

While early studies investigated psychotherapy following completion of ketamine treatment, there is growing interest in combining psychotherapy with ketamine earlier in the treatment course to leverage its unique therapeutic mechanisms. Recent literature has proposed distinguishing between two approaches to such integration: simultaneous psychotherapy (often described as ketamine-assisted psychotherapy [KAP]), where psychotherapy is delivered during ketamine sessions, and concurrent psychotherapy (referred to as ketamine combined with psychotherapy [KCP]), where psychotherapy is delivered while ketamine treatment is ongoing but separately from dosing sessions [25]. Although simultaneous approaches have been increasingly adopted in clinical practice, the evidence supporting their efficacy remains limited [20,26]. In contrast, KCP delivers structured, manualized psychotherapy in a conventional therapeutic setting during the period in which ketamine-induced neurobiological changes may facilitate learning and behavioural change [25]. Clinical trials have begun to evaluate this concurrent treatment model, including a recent randomized controlled trial combining esketamine and CBT that provides initial evidence for the feasibility and potential efficacy of integrating structured psychotherapy during a course of repeated treatments [27].

The rationale for combining psychotherapy with ketamine is further supported by evidence implicating neuroplasticity in both depression and ketamine response. Dysregulation of neuroplasticity is linked to the pathophysiology of depression, consistent with synaptic weakening, neuronal atrophy, and loss of connectivity in vulnerable brain regions, particularly the prefrontal cortex and hippocampus [28]. A growing literature suggests that ketamine and the serotonergic psychedelics share key down-stream neurobiological mechanisms related to facilitating adaptive neuroplasticity [29,30]. Via its primary receptor target, ketamine can upregulate glutamate release and excitatory neuronal activity, brain-derived neurotrophic factor (BDNF) and mammalian target of rapamycin (mTOR) signaling [31], the expression of synaptic proteins [32], and long-term frontocortical structural plasticity [33], predominantly in the prefrontal cortex. This is hypothesized to reduce stress-induced structural and functional deficits in depression, potentially through modulation of pathological limbic circuitry, which may underlie the sustained treatment-induced behavioural adaptations (e.g., stress coping, emotional processing, and cognition) and reduction in clinical symptoms [34].

Together, these findings suggest that ketamine-induced neuroplasticity may create a therapeutic window during which adaptive behavioural change can be facilitated. Concurrent treatment with ketamine and psychotherapy may harness this period of enhanced plasticity, allowing behavioural experiences to reinforce neural pathways and potentially improve the durability of antidepressant response while reducing the risk of relapse. BA may be particularly well suited to this approach, as it is a proven psychological treatment for depression with demonstrated efficacy for both acute treatment [35] and relapse prevention [36]. Preliminary evidence also suggests that ketamine has anti-anhedonic effects and modulates brain circuits related to reward and motivation in patients with depression [37]. As BA aims to increase engagement in meaningful activities and environmental reinforcement, it may complement these neurobiological effects by promoting behavioural engagement during active ketamine treatment.

### Aims and objectives

The first aim of the study is to estimate the magnitude and direction of differences in depressive symptom change from baseline to week 3 between participants receiving concurrent BA with IV ketamine and those receiving IV ketamine alone. The second aim is to estimate between-group differences in clinically meaningful antidepressant outcomes at week 3, including response and remission rates. Longer-term maintenance of antidepressant outcomes through week 15 will be examined as a secondary outcome among participants who meet criteria to continue treatment.

The third aim is to estimate between-group differences in patient-reported functional outcomes, including quality of life, anhedonia, physical activity, and functional disability, during treatment (week 3) and at treatment completion (week 15, where applicable). The central hypothesis is that participants receiving concurrent ketamine and BA will demonstrate preliminary evidence of benefit, reflected by greater improvements in depressive symptoms and patient-reported functional outcomes compared with those receiving ketamine alone.

## Methods

### Trial overview

This is a single-site, prospective, parallel-arm, randomized, proof-of-concept clinical trial designed to estimate the preliminary effects of augmenting ketamine treatment with concurrent BA. The full schedule of enrollment, interventions and assessments appears in **Fig 1**. The study design is visualized in **Fig 2**. Eligible participants will be randomized to one of two treatment arms at a 1:1 ratio using an online randomization module with randomly permuted blocks of 4. Participants randomized to the intervention arm receive concurrent IV ketamine and BA initiated at treatment onset. Participants randomized to the control arm receive IV ketamine alone. During the induction phase (weeks 1-3), participants in both arms will receive IV ketamine twice weekly for three weeks. Participants in the intervention arm will also receive BA twice weekly during this phase. In both arms, participants achieving an antidepressant response during the induction phase (≥ 50% reduction in depression severity as assessed by blinded raters using the Montgomery Åsberg Depression Rating Scale [MADRS] [38]) will proceed to undergo an additional 12 weeks of ketamine infusions in the maintenance and discharge preparation phases (weekly for 8 weeks, then every other week for 4 weeks, respectively). Intervention arm responders will continue an additional 12 weeks of BA therapy in the maintenance and discharge preparation phases (weekly for 8 weeks, then every other week for 4 weeks) to complete a full course of therapy. Induction phase nonresponders will cease receiving ketamine infusions; those randomized to the control arm will exit the study, whereas intervention arm nonresponders may continue BA therapy despite discontinuation of ketamine. Participants will remain on a stable concomitant medication regimen throughout the study, with no changes permitted during the treatment period. Clinical assessments will be completed at baseline (week 0), mid-induction phase (week 1.5; after three ketamine infusions), post-induction (week 3; after six ketamine infusions), and following the discharge preparation phase (week 15, where applicable). Participant recruitment began in November 2026, and is expected to complete in May 2029. Data collection is expected to be completed in September 2029, with results expected in November 2029.

**Fig 1.**
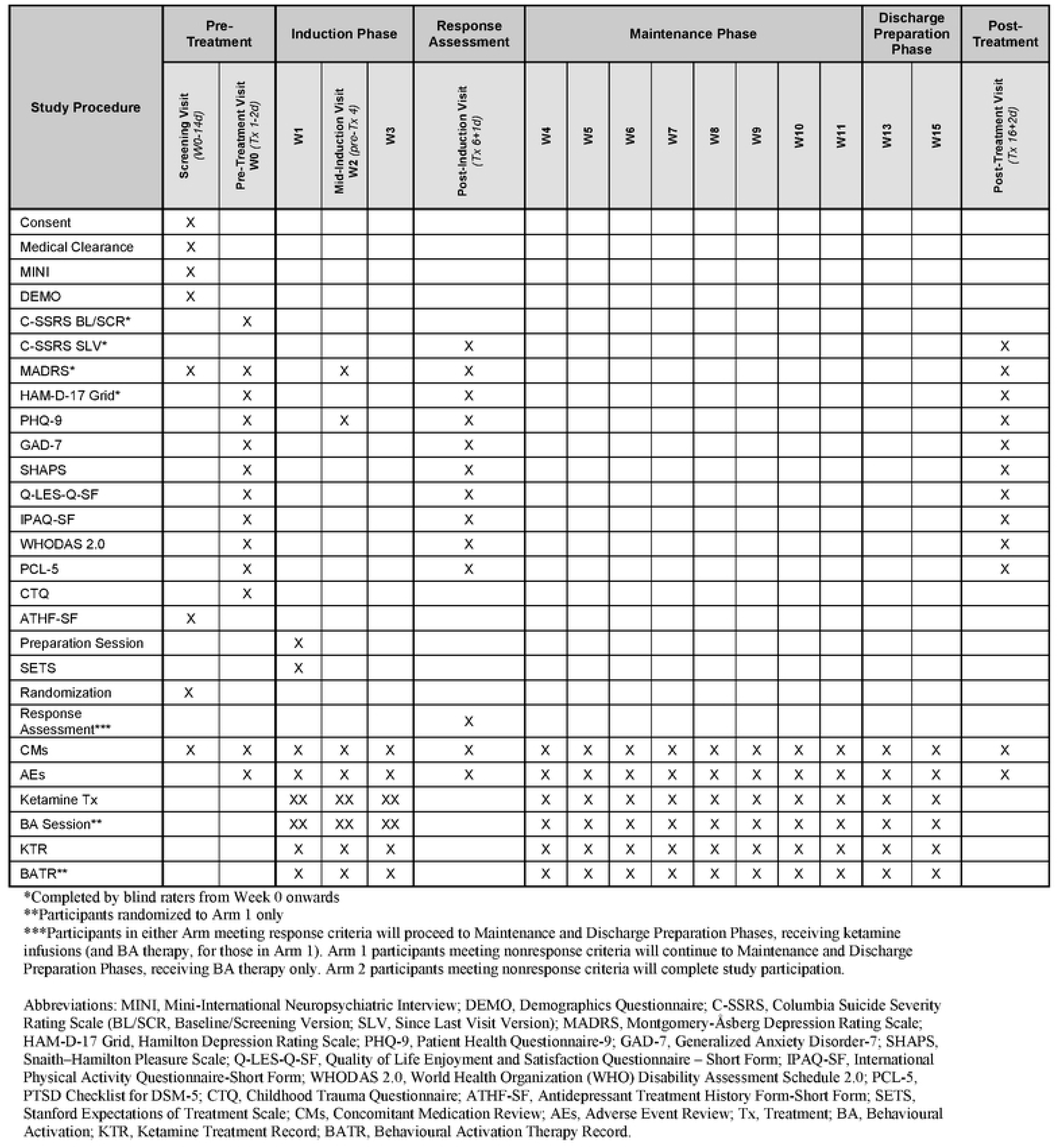
Schedule of enrollment, interventions and assessments.

**Fig 2.**
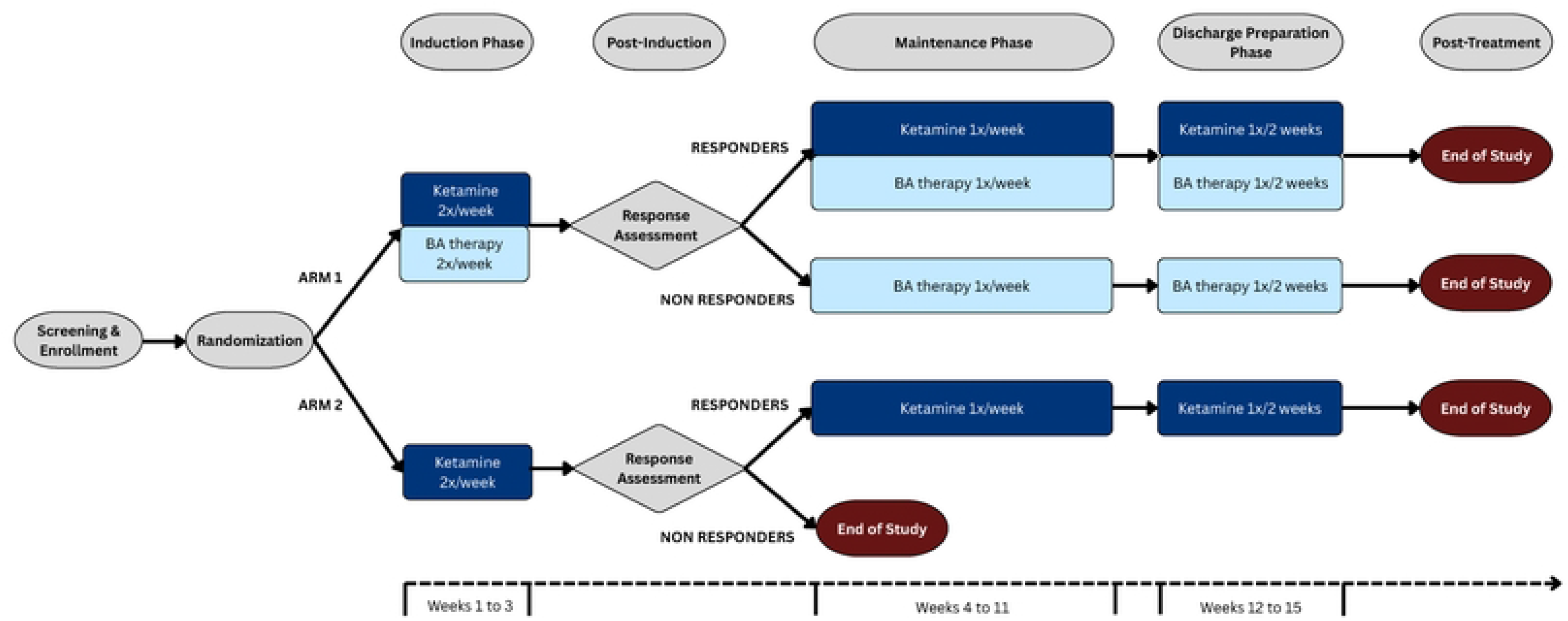
Study design.

A patient advisor with lived experience of a mood disorder contributed to the study design of the trial. The study protocol was approved by The Royal’s Research Ethics Board (REB) (REB# 0364) on April 15, 2026. The most recent study protocol version (version 5) was approved on August 28, 2026. The trial was registered at ClinicalTrials.gov (NCT07801703). The manuscript supporting information provides the SPIRIT Checklist (**S1 File**) and the approved study protocol (**S2 File**). Trial results will be disseminated through peer-reviewed publications and scientific presentations, regardless of study findings.

### Participants

Sixty participants aged 18-65 years will be recruited from The Royal’s clinical programs, physician referrals, and self-referral through the community or through ClinicalTrials.gov. Recruitment is expected to occur over a 2-year period. The study inclusion and exclusion criteria are summarized in **Table 1**.

**Table 1.** Inclusion and exclusion criteria for study participants.

| *Inclusion criteria* |
|---|
| • English speaking |
| • Ages 18-65 years |
| • Diagnosis of major depressive disorder |
| • Currently in a moderate to severe depressive episode (MADRS ≥ 22) |
| • Suboptimal response to at least two appropriate trials of antidepressant medication, in the current depressive episode |
| • Willing to adhere to treatment protocols (maintain stable concomitant medications, abstain from prohibited medications, arrange ride home from ketamine treatments) |
| *Exclusion criteria* |
| • Not medically cleared to receive ketamine (BMI ≥ 35, cardiovascular disease, hepatic impairment, pregnancy, substance use disorder, psychotic disorder, seizure disorder, neurocognitive disorder, ketamine intolerance) |
| • Concurrent use of psychotherapy, ECT, rTMS, ketamine or psychedelics |

BMI, body mass index; ECT, electroconvulsive therapy; MADRS, Montgomery Åsberg Depression Rating Scale; rTMS, repetitive transcranial magnetic stimulation

### Procedure

Participants will provide written informed consent, obtained by delegated study staff, before initiation of any study-related procedures. At the screening visit, participants will undergo various assessments to confirm eligibility. Diagnosis of MDD according to the Diagnostic and Statistical Manual for Mental Disorders, Fifth Edition (DSM-5) criteria [39], will be confirmed using the MINI International Neuropsychiatric Interview (MINI) Version 7.0.2 [40]. Participants will undergo medical clearance, including collection of medical history, measurement of height, weight, and vital signs, and toxicology and pregnancy screening. For participants with relevant cardiovascular or hepatic medical history, standard laboratory tests and electrocardiography may be performed at the treating physician’s discretion. Depressive symptom severity will be assessed using the MADRS. The Antidepressant Treatment History Form (ATHF) [41] will be used to assess pharmacological treatment history (type, dose, duration). Following the screening visit, eligible participants will be enrolled in the study and randomized to a treatment arm. Study participation is voluntary and participants may withdraw from the study at any time at their decision. Study participants may also be withdrawn from the study if deemed in their best interest by the study physician (e.g., due to adverse events or safety concerns).

### Interventions

#### Ketamine infusions

In both arms, racemic ketamine hydrochloride will be administered intravenously at a fixed dose of 0.5 mg/kg diluted in 0.9% saline and infused over 40 minutes using an infusion pump. Ketamine infusions will be administered under medical supervision with continuous cardiorespiratory monitoring in the BMO Innovative Clinic for Depression, a hospital-based ketamine clinic within The Royal, in Ottawa, ON, Canada. At each infusion visit, clinical staff will document treatment response, side effects, adverse events, concomitant medications, and participant suitability for continued treatment. Prior to the first ketamine infusion, all participants will receive a standardized 30-minute preparation session. This session will include discussion of treatment expectations and goals, completion of the Stanford Expectations of Treatment Scale (SETS) [42], instruction in a brief mindfulness exercise, and an opportunity to address any questions or concerns regarding ketamine treatment. The session is intended to standardize treatment preparation and will be provided to both treatment arms. It will not include behavioural activation techniques or other structured psychotherapy components.

#### Behavioural activation

Participants randomized to the intervention arm will receive 16 BA sessions over 15 weeks, delivered at the same frequency as ketamine infusions. BA will be initiated concurrently with ketamine during the first week of the induction phase and delivered in one-hour sessions offered virtually or in person, according to participant preference. BA sessions may occur on the same day as ketamine treatments but are not delivered during or immediately following ketamine administration.

The BA therapy protocol is based on the approach described by Martell et al. (2022) [43], which focuses on increasing engagement in meaningful, rewarding activities while reducing behavioural avoidance. Through functional behaviour analysis, participants identify relationships among their behaviours, thoughts, emotions, and environmental context to identify conditions that maintain, increase, or weaken maladaptive behaviours and guide treatment planning. Other techniques include self-observation and self-report, development of activity hierarchies, behaviour programming, behavioural rehearsal and modelling, and contingency management. Between-session homework will focus on developing relevant and rewarding day-to-day routines that provide reinforcement within each participant’s environment. BA sessions will be delivered by trained study psychiatrists who are also involved in ketamine treatment delivery. An independent expert will assess BA treatment fidelity through evaluation of therapist competence and adherence to the BA model. One therapy session audiotape from sessions 4-14 will be randomly selected for each participant receiving BA using a computer-generated random number sequence. Selected sessions will be rated using the Quality of Behavioural Activation Scale (QBAS) [44].

### Clinical measures

Participants in both arms will be clinically assessed on an identical schedule. Clinical raters will receive standardized training in the administration of measures of interest and will be assessed for inter-rater reliability. Raters will remain blind to treatment arm and will not otherwise be involved in the study, while participants will be instructed not to disclose their treatment arm during assessments. On visits consisting of both clinical scales and treatment, clinical ratings and self-report questionnaires will be administered immediately prior to treatment.

The primary outcome is the estimated between-group difference in change in MADRS scores from baseline to end of the induction phase (week 3). The MADRS, a 10-item scale designed to measure depression severity with sensitivity to detecting changes in depressive symptoms following treatment, will be administered by a trained blind rater not involved in treatment using the Structured Interview Guide for the Montgomery Åsberg Depression Rating Scale (SIGMA) [45]. The same blind rater will complete clinical assessments for individual participants throughout the trial where feasible. Additional blind rater-administered assessments will include the Columbia Suicide Severity Rating Scale (C-SSRS) [46], and Hamilton Depression Rating Scale (HAM-D) [47]. Clinical assessments will be administered at the following time points: baseline (week 0), mid-induction (week 1.5; after three ketamine infusions, MADRS only), post-induction (week 3; after six ketamine infusions), and following the discharge preparation phase (week 15, where applicable).

Participants will complete self-report questionnaires on the same schedule as the above-listed clinical assessments. Self-report scales include the Patient Health Questionnaire-9 (PHQ-9) [48], Generalized Anxiety Disorder-7 (GAD-7) [49], Quality of Life Enjoyment and Satisfaction Questionnaire-Short Form (Q-LES-Q-SF) [50], Snaith-Hamilton Pleasure Scale (SHAPS) [51], International Physical Activity Questionnaire (IPAQ-SF) [52], World Health Organization Disability Assessment Schedule (WHODAS 2.0) [53], and the Posttraumatic Stress Disorder (PTSD) Checklist for DSM-5 (PCL-5) [54]. The Childhood Trauma Questionnaire (CTQ) [55] and Stanford Expectations of Treatment Scale (SETS) will be collected at baseline only. Sociodemographic data (including self-reported sex, gender, and race/ethnicity) will also be collected from participants at baseline using self-report forms.

### Data management and analysis

Study data will be collected and managed using Research Electronic Data Capture (REDCap) [56] within the Cardio-Neuro-Mind Data Platform (CNMDP) [57], a secure research data management platform that supports standardized data capture, storage, quality assurance, governance, and data sharing. Participant data will be coded and stored securely, with access restricted to authorized study personnel to maintain participant confidentiality.

The planned sample size is N=60 (30 participants per treatment arm), chosen based on feasibility and its capacity to provide preliminary estimates of treatment effects. Given the proof-of-concept nature of the trial and the anticipated modest incremental effect of BA when added to ketamine, the study is designed to estimate treatment effects rather than provide a definitive efficacy evaluation.

Modified intent-to-treat analyses will include all randomly assigned participants with baseline measurements and at least one post-baseline measurement. A linear mixed-effects model will be used to evaluate change in MADRS total scores between treatment groups across assessment time points from baseline (week 0) to post-induction (week 3), with mid-induction (week 1.5) included as an additional MADRS assessment time point. The model will assess the effects of time, treatment group, and their interaction, with the estimated between-group difference in change in MADRS scores from baseline to post-induction serving as the primary outcome. Between-group differences will be reported as estimated mean differences with 95% confidence intervals and standardized effect sizes to characterize the magnitude and direction of preliminary treatment effects. Exploratory analyses of time-by-treatment interactions will be interpreted descriptively. A secondary, exploratory model will examine changes in depressive symptom severity through the post-discharge preparation phase (week 15).

Clinically meaningful antidepressant outcomes, including response (≥50% improvement in MADRS scores from baseline) and remission rates (MADRS scores ≤10) [58], will be estimated and compared descriptively between groups at week 3. Longer-term outcomes through week 15 will be examined as a secondary analysis among participants who continue treatment.

For participant-reported symptoms and functioning, linear mixed-effects modeling will be used to evaluate the trajectory of change in scores for each self-report scale across assessment time points (baseline [week 0] and post-induction [week 3]), with changes up to the post-discharge preparation phase (week 15) examined as secondary analyses. Effect estimates and confidence intervals will be used to characterize the magnitude and direction of between-group differences in patient-reported outcomes. Given the proof-of-concept nature of the study, analyses will focus on estimating treatment effects rather than definitive hypothesis testing.

#### Data and safety management

An independent data and safety monitoring board will oversee participant safety and trial conduct, including review of adverse events and protocol deviations. Formal trial monitoring will occur approximately every 6 months, or more frequently as needed. No interim efficacy analyses are planned.

## Discussion

Ketamine has emerged as a promising rapid-acting intervention for TRD; however, a key challenge for its long-term clinical implementation is the durability of antidepressant response following treatment discontinuation. Although continued ketamine or esketamine treatment can maintain antidepressant effects, there remains a need to identify evidence-based strategies that can sustain ketamine’s clinical benefits beyond the acute treatment course.

Initial approaches to prolong the effects of ketamine focused on sequential psychological treatments delivered after completion of ketamine treatment. More recently, interest has shifted toward integrating psychotherapy during the ketamine treatment period, motivated, in part, by the rapidly evolving field of serotonergic psychedelic-assisted psychotherapy research [59]. The present trial is among the early studies prospectively evaluating concurrent ketamine and structured psychotherapy for the treatment of depression [27,60], aligning with the ketamine combined with psychotherapy (KCP) model proposed in a recent conceptual framework [25]. Together, these emerging studies will help clarify which psychotherapeutic approaches, timing, and treatment models may optimize outcomes during ketamine treatment.

The present study is a proof-of-concept, pragmatic, randomized trial evaluating concurrent IV ketamine and BA compared with IV ketamine alone in individuals with TRD and assessing both depressive symptoms and patient-reported functional outcomes across the treatment course. This study addresses an important gap, as clinical trials have clearly established the antidepressant efficacy of ketamine, yet less is known about how reductions in depressive symptoms translate into improvements in functioning for patients. Importantly, BA is associated with improvements in behavioural engagement and functioning in depression [23], outcomes that may complement reductions in depressive symptoms and are particularly relevant to longer-term recovery. However, evaluating adjunctive psychotherapy during ketamine treatment presents a unique challenge, as both treatment groups will receive an intervention with established antidepressant efficacy and any additional benefit associated with BA is expected to be incremental.

The study has several strengths, including its randomized design and use of blinded clinical raters, which strengthen the validity of comparisons between treatment groups. Conducting the study within an academic hospital-based interventional psychiatry setting allows for prospective, standardized treatment procedures and consistent outcome assessment. Additionally, formal assessment of BA treatment fidelity will evaluate therapist adherence to the BA protocol and enhance reproducibility of the intervention model.

There is a significant opportunity to improve longer-term outcomes for individuals with TRD receiving ketamine treatment, who remain at risk of relapse of depressive symptoms after treatment is completed. The results of this clinical trial may provide preliminary evidence to inform the design of future definitive trials and determine whether concurrent BA and ketamine treatment warrants further evaluation. By estimating the magnitude and direction of between-group differences in depressive symptoms and patient-reported functional outcomes, this study will provide important preliminary data regarding the potential role of concurrent BA as an adjunctive treatment approach.

## Data Availability

No datasets were generated or analysed during the current study. All relevant data from this study will be made available upon study completion.

## Acknowledgments

We thank Dr. Michelle Todd for her planned role in independently verifying adherence to the psychotherapy protocol and Aster Javier and Arunan Srikanthanathan for their planned contributions as blinded clinical raters for the trial.

## Supporting Information

**S1 File.** Spirit checklist.

**S2 File.** Study protocol.

